# Long-term Cumulative Daytime and Nighttime Heat Exposure and Hypertension Hospitalization Among U.S. Medicare Beneficiaries

**DOI:** 10.64898/2026.12.22.26370918

**Authors:** Siqi Zhang, Yongfei Wang, Harlan M. Krumholz, Yuan Lu, Kai Chen

## Abstract

**Background and Aims:** Short-term heat exposure has been associated with blood pressure changes. We examined associations of long-term cumulative daytime and nighttime heat intensity with hypertension hospitalization among older U.S. adults.

**Methods:** This nationwide cohort study included 63.2 million Medicare beneficiaries aged ≥ 65 years during 2017-2022. Using Daymet data, we summed daily maximum and minimum temperature exceedances above ZIP code-specific 90th percentile thresholds to calculate annual cumulative daytime and nighttime heat intensity, respectively. Heat days were classified as daytime-only, nighttime-only, or compound day-night heat. We used quasi-Poisson regression to estimate relative risks (RRs) of first hypertension hospitalization associated with two-year average heat intensity.

**Results:** We identified 2,688,312 first hypertension hospitalizations during follow-up. An interquartile range increase in daytime heat intensity was associated with higher hospitalization risk (RR: 1.037; 95% CI: 1.030-1.044), whereas no significant association was observed for nighttime heat intensity. Among the three heat day types, compound day-night heat intensity showed the strongest association (RR: 1.033; 95% CI: 1.026-1.041). Further decomposition of daytime heat intensity into daytime-only and daytime component of compound heat showed a positive association only for the compound component. Under a hypothetical cap on daytime heat intensity at the 25th percentile, we estimated 8,200 fewer hospitalizations annually (1.8% of observed hospitalizations).

**Conclusions:** Higher cumulative daytime heat intensity, particularly when co-occurring with nighttime heat, was associated with increased risk of first hypertension hospitalization among older adults. These findings highlight the importance of considering cumulative heat intensity and daytime-nighttime co-occurrence in heat-risk assessment and seasonal healthcare preparedness.

## Introduction

Hypertension affects 71.6% of U.S. adults aged 60 years or older and is a major risk factor for cardiovascular disease (CVD) and premature death.^1,2^ Among U.S. Medicare beneficiaries, the annual hospitalization rate for acute hypertension increased from 51.5 to 125.9 per 100,000 beneficiary-years between 1999 and 2019, and 24.0% of these hospitalized patients were readmitted within 90 days of discharge and 3.7% died within 90 days of admission during 2017-2019.^3^ Over the past decades, extreme heat has become increasingly frequent and intense. The 2026 Lancet Countdown reported that U.S. adults aged 65 years or older experienced approximately 11 heatwave days per year during 2021-2025, an 82% increase compared with 1986-2005.^4^ Despite the potential effects of heat exposure on blood pressure regulation, its association with hypertension hospitalization is poorly understood.

Existing evidence linking heat exposure to hypertension-related outcomes is mostly from studies of short-term exposure. A meta-analysis of short-term studies reported a decreased risk of hypertension morbidity associated with increased temperature, with substantial between-study heterogeneity, suggesting lack of conclusive findings across populations.^5^ This pooled inverse association is consistent with lower blood pressure at higher ambient temperatures, potentially due to peripheral vasodilation during heat exposure.^6^ An experimental study in mice found that heat exposures transiently reduced blood pressure by approximately 10 mmHg; however, repeated heat stress increased leukocyte rolling and adhesion to the vascular endothelium, indicating an inflammatory vascular response.^7^ These findings suggest that short-term reductions in blood pressure may not fully capture the adverse vascular effects of repeated heat exposure.

Evidence on the health impacts of cumulative heat exposures over months or years remains limited and has focused mainly on broader cardiovascular hospitalization or mortality. For instance, among U.S. Medicare beneficiaries, higher summer average temperatures were associated with an increased risk of CVD hospitalization,^8^ and greater heatwave frequency was linked to increased annual cardiovascular mortality.^9^ A prospective cohort study in China also found a higher risk of incident hypertension with long-term cumulative exposure to short-duration heat extremes, although the association with heatwaves was not statistically significant.^10^ Whether cumulative heat exposure is associated with hypertension hospitalization in older adults remains unclear.

Daytime heat exposure increases cardiac demands for heat dissipation, whereas nighttime heat may disrupt sleep and impair autonomic recovery.^11,12^ A nationwide study reported different short-term exposure-response relationships between daytime and nighttime heatwaves and cardiac mortality.^13^ Furthermore, compound day-night heatwaves have been associated with higher cardiovascular mortality risks than either daytime-only or nighttime-only heatwaves.^13,14^ However, to our knowledge, no studies have distinguished the long-term associations of daytime versus nighttime heat exposure with hypertension hospitalization, or assessed the effect of compound day-night heat exposure.

In this nationwide cohort study, we examined the association between long-term daytime and nighttime heat exposure and first hypertension hospitalization during follow-up among Medicare beneficiaries aged 65 years or older during 2017-2022. We used two-year moving averages of annual cumulative heat intensity to assess mutually adjusted associations for daytime and nighttime heat, and compared associations for daytime-only, nighttime-only, and compound day-night heat. We also estimated the attributable burden of hypertension hospitalization and examined effect modification by individual characteristics and climate regions.

## Methods

### Study population

This nationwide cohort study included Medicare beneficiaries enrolled in Fee-for-Service (FFS) or Medicare Advantage (MA) during 2017-2022 who were aged 65 years or older at study entry and lived in the contiguous U.S. Enrollment data were obtained from the Medicare Master Beneficiary Summary file, containing information on age, sex, race and ethnicity, Medicaid eligibility (an indicator of low socioeconomic status), Medicare program (FFS or MA), date of death (if applicable), and 5-digit ZIP code of residence. Age, Medicaid eligibility, Medicare program, and residential ZIP code were updated annually. Hospital admissions were identified from Medicare inpatient records obtained from the Integrated Data Repository, which included FFS claims, MA encounter data, and hospital-submitted MA claims.

The study outcome is the first hospitalization with a principal diagnosis of hypertension (International Classification of Diseases, Tenth Revision [ICD-10] codes: I10-I15) during follow-up. Beneficiaries were followed from January 1, 2017, or the date of Medicare enrollment until the first hospitalization for hypertension, death, disenrollment, or the end of the study period (December 31, 2022), whichever came first. We excluded beneficiaries with missing individual- or area-level covariates or environmental exposures and those who contributed no person-time at risk due to death in the first year of follow-up without a hypertension hospitalization.

Institutional review board approval for this study was obtained through the Yale University Human Investigation Committee and informed consent was waived.

### Heat exposure assessment

Daily maximum (Tmax) and minimum (Tmin) air temperature at a 1 km spatial resolution across the contiguous U.S. were obtained from Daymet version 4 for 1981-2022.^15^ Gridded data were aggregated to ZIP Code Tabulation Areas (ZCTAs) using population-weighted area-of-intersection averaging. Exposure data were linked to Medicare beneficiaries’ residential ZIP codes using a ZIP code-ZCTA crosswalk.

We used Tmax and Tmin as indicators of daytime and nighttime heat, respectively. ZIP code-specific daytime and nighttime heat thresholds were defined as the 90th percentiles of daily Tmax and Tmin during the warm season (May-October) of 1981-2010 (reference period), respectively, to account for local climatic conditions and population adaptation. A daytime (nighttime) heat day was defined as a day with Tmax (Tmin) exceeding the corresponding threshold. Daily daytime and nighttime heat intensity were quantified as the degrees above the respective thresholds, with values at or below the thresholds set to zero. Annual cumulative daytime and nighttime heat intensity were calculated by summing the daily heat intensity across all heat days of each calendar year, which integrated both the frequency and magnitude of heat. Two-year averages of the annual values in the current and preceding years (lag 0-1 years) were used in the primary analysis.

For secondary analysis, each heat day *t* was classified into one of the three mutually exclusive types based on Tmax on day *t* and Tmin on day *t + 1*: daytime-only heat (only Tmax exceeded its threshold), nighttime-only heat (only Tmin exceeded its threshold), and compound day-night heat (both Tmax and Tmin exceeded their thresholds). This temporal alignment accounts for the typical occurrence of daily Tmin around dawn, allowing nighttime heat to be matched with the preceding daytime heat.^16,17^ We calculated annual cumulative daytime-only and nighttime-only intensity by summing Tmax and Tmin exceedances on the corresponding heat days, and compound day-night heat intensity by summing both Tmax and Tmin exceedances on compound heat days. For exploratory analysis, compound heat intensity was further separated into its daytime and nighttime components, calculated by summing Tmax and Tmin exceedances, respectively, on compound heat days.

### Covariates

ZIP code-level covariates included area-level sociodemographic, behavioral, and environmental factors. Sociodemographic factors were obtained from the American Community Survey, including the proportion of older adults and residents of racial and ethnic minorities, poverty and low educational attainment among older adults, lack of broadband internet, household crowding, housing cost burden, unemployment, and population density. The prevalence of health risk factors (binge drinking, smoking, physical inactivity, and obesity) and healthcare access indicators (routine annual checkups and cholesterol screening) were obtained from the Centers for Disease Control and Prevention (CDC) PLACES dataset. Summer (June-August) mean Normalized Difference Vegetation Index (NDVI) from the PKU GIMMS NDVI project was used as an indicator of greenness. These variables were collected annually for 2017-2022, with missing values linearly interpolated from available years. Urbanicity was defined using the 2020 Rural-Urban Commuting Area (RUCA) code (urban: 1-3; suburban/rural: 4-10), and ZIP codes were classified into nine climate regions defined by NOAA.

Environmental covariates included annual average concentrations of daily mean fine particulate matter (PM_2.5_) and daily maximum 8-hour average ozone (O_3_), annual mean relative humidity, and warm-season (May-October) and cold-season (November-April) mean temperatures. Daily PM_2.5_ concentrations were obtained from the USHighAirPollutants Dataset^18^ and daily maximum 8-hour average O_3_ concentrations were estimated by Liu et al.^19^ Daily relative humidity was derived from Daymet air temperature and water vapor pressure.^20^ We used two-year moving averages (lag 0-1 years) of environmental covariates in the primary analysis, consistent with the exposure window for heat intensity.

### Statistical analysis

We applied quasi-Poisson regression to examine the longitudinal associations between long-term heat exposure and the risk of first hypertension hospitalization during follow-up. Individual-level follow-up and inpatient data were first aggregated into counts of first hypertension hospitalizations and person-years at risk for each stratum defined by ZIP code, calendar year, age group at study entry (65-69, 70-74, 75-79, 80-84, 85-89, or ≥ 90 years), sex (male or female), race and ethnicity (non-Hispanic White, non-Hispanic Black, Hispanic, or others), Medicaid eligibility (no or yes), and Medicare program (FFS or MA). Hospitalization counts were modeled with the log of person-years as offset and stratum-specific intercepts to allow baseline hospitalization rates to vary across various combinations of individual characteristics. This approach is computationally efficient for large cohort analysis and yields effect estimates comparable to those from the stratified Cox proportional hazards model.^21^

In the primary analysis, daytime and nighttime heat intensity were included in the regression model simultaneously to estimate their mutually adjusted associations. Each exposure was modeled using a penalized cubic spline to allow for potential nonlinearity, with smoothing parameters estimated by restricted maximum likelihood. Models were adjusted for ZIP code-level sociodemographic status, health risk factors, healthcare access, and summer NDVI as linear terms; annual averages of PM_2.5_, O_3_, and RH, and warm- and cold-season mean temperatures using natural cubic splines with three degrees of freedom; and indicator variables for calendar year, climate region, Medicare program, and RUCA code. Seasonal mean temperatures were adjusted to separate the effects of heat extremes from those of a generally warmer climate and control for the effects of cold. Effect estimates are presented as relative risks (RRs) and 95% confidence intervals (CIs) for an increase in each heat exposure metric from the 25th to the 75th percentile of its person-year-weighted distribution while holding the other exposure constant. The 95% CIs were estimated using ZIP code-clustered sandwich standard errors to account for within-ZIP correlation.

In secondary analyses, the regression model included daytime-only, nighttime-only, and compound day-night heat intensity with the same specification and model adjustment as the primary analysis.

To quantify the heat-related burden, we estimated the number of hypertension hospitalizations attributable to each heat exposure metric under a scenario that reduced heat exposure levels above the 25th percentile to the 25th percentile, while holding other exposures at their observed levels. Using the observed hospitalization counts and the RRs comparing the observed and counterfactual exposures based on the fitted exposure-response function, we calculated the attributable fraction, average annual number of attributable hospitalizations, and attributable rate per 10,000 person-years. Empirical 95% CIs (95% eCIs) were derived from 1,000 Monte Carlo samples of the spline coefficients drawn from a multivariate normal distribution with the ZIP code-clustered covariance matrix.

In exploratory analyses, we further examined whether the associations of daytime and nighttime heat intensity with hypertension hospitalization differed between heat occurring alone and as part of compound day-night heat. We jointly modeled daytime-only heat intensity and the daytime component of compound heat intensity, adjusting for nighttime-only heat intensity. A similar model was fitted for nighttime-only heat intensity and the nighttime component of compound heat intensity, adjusting for daytime-only heat intensity. Both models used the same spline specifications and non-heat exposure covariates as the primary analysis, but adjusted for daytime-only or nighttime-only heat intensity instead of total daytime or nighttime heat intensity. This was to reduce collinearity, as total heat intensity included the daytime or nighttime component of compound heat, which was highly correlated with the other compound component already in the model. For direct comparison, we estimated RR for a common 10 °C-days increase within each model (increase from 5 to 15 °C-days for daytime heat and from 10 to 20 °C-days for nighttime heat) based on overlapping exposure distributions.

In effect modification analyses, we fitted the primary model within subgroups by age (65-74 or ≥ 75 years), sex (male or female), race and ethnicity (non-Hispanic White, non-Hispanic Black, or Hispanic), Medicaid eligibility (no or yes), urbanicity (urban or suburban/rural), and climate region. For subgroups except for climate region, RRs were estimated for the same exposure increment derived from the entire study population. For climate regions, region-specific 25th and 75th percentiles were used considering the substantial regional differences in heat intensity. We also evaluated effect modification on the absolute scale using standardized rate differences, calculated as the differences in predicted hospitalization rates per 10,000 person-years for the 25th-to-75th percentile exposure contrast, standardized to the observed distribution of covariates within each subgroup. Between-group differences were tested using Cochran’s Q test. P values were adjusted for multiple testing across the six potential effect modifiers using the Benjamini-Hochberg false discovery rate (BH-FDR) method.

Several sensitivity analyses were conducted to assess the robustness of our findings. First, daytime and nighttime heat intensity were analyzed separately in single-exposure models. Second, heat exposure metrics were modeled as linear terms. Third, we used alternative heat exposure metrics (Supplementary Text S1). Fourth, we adjusted for annual mean temperature instead of warm- and cold-season mean temperatures. Fifth, we additionally adjusted for the percentages of households with air conditioning (AC) at the ZCTA level for the year 2015.^22^ Sixth, we used two alternative averaging windows for heat exposures and environmental covariates: the current and two preceding calendar years (lag 0-2 years) and the two preceding calendar years (lag 1-2 years). Seventh, we excluded data from 2020-2022 to reduce the potential impact of COVID-19.

All statistical analyses were performed using R software (version 4.4.1). All statistical tests were two-sided with a significance level of 0.05.

## Results

The final analytical cohort comprised 63,200,979 Medicare beneficiaries aged ≥ 65 years residing in 37,476 ZIP codes in the contiguous U.S. (Supplementary Figure S1), contributing 296.0 million person-years of follow-up during 2017-2022. The mean age at study entry was 71.9 years (SD: 7.7), 55.1% were female, 82.5% were non-Hispanic White, 12.6% were eligible for Medicaid at some point during follow-up, and 79.5% resided in urban areas (Table 1). During the follow-up period, 2,688,312 beneficiaries (4.3%) were hospitalized for hypertension.

**Table 1.** Characteristics of Medicare beneficiaries aged ≥ 65 years.

| **Characteristic** | **All beneficiaries (n = 63,200,979)** |
|---|---|
| Age at study entry, years, mean (SD) | 71.9 (7.7) |
| Age group, n (%) |  |
| 65-74 years | 45,117,135 (71.4) |
| ≥ 75 years | 18,083,844 (28.6) |
| Sex, n (%) |  |
| Male | 28,385,502 (44.9) |
| Female | 34,815,477 (55.1) |
| Race and ethnicity, n (%) |  |
| Non-Hispanic White | 52,130,696 (82.5) |
| Non-Hispanic Black | 6,010,914 (9.5) |
| Hispanic | 1,813,256 (2.9) |
| Other | 3,246,113 (5.1) |
| Medicaid eligibility during follow-up, n (%) |  |
| Never eligible | 55,242,634 (87.4) |
| Ever eligible | 7,958,345 (12.6) |
| Medicare program at study entry, n (%) |  |
| Fee-for-service | 41,985,878 (66.4) |
| Medicare Advantage | 21,215,101 (33.6) |
| Urbanicity of residence, n (%) |  |
| Urban | 50,213,263 (79.5) |
| Suburban/rural | 12,987,716 (20.5) |
| Climate region, n (%) |  |
| Northeast | 13,019,138 (20.6) |
| Northern Rockies and Plains | 1,093,275 (1.7) |
| Northwest | 2,720,972 (4.3) |
| Ohio Valley | 10,120,462 (16.0) |
| South | 7,916,999 (12.5) |
| Southeast | 12,345,623 (19.5) |
| Southwest | 3,284,495 (5.2) |
| Upper Midwest | 5,167,820 (8.2) |
| West | 7,532,195 (11.9) |
| First hypertension hospitalization, n | 2,688,312 |
| Daytime heat intensity, °C-days, median (IQR)<sup>a</sup> | 28.4 (16.8-43.2) |
| Nighttime heat intensity, °C-days, median (IQR)<sup>a</sup> | 37.4 (27.7-49.4) |

<sup>a</sup>Daytime and nighttime heat intensity values were averaged over the current and preceding years (lag 0-1 years) and summarized using person-year weights in the primary analysis sample.

Across ZIP-years, the mean two-year average annual daytime and nighttime heat intensity was 32.3 °C-days (SD: 21.4) and 41.6 °C-days (SD: 21.1), respectively (Supplementary Table S1). Daytime and nighttime heat intensity were moderately correlated (Spearman correlation coefficient r = 0.58; Supplementary Figure S2). The mean compound day-night heat intensity was 47.7 °C-days (SD: 34.4). Heat intensity was highly correlated with heatwave intensity (r > 0.99) and the number of heat days (r = 0.84 for daytime and 0.66 for nighttime), as well as heat intensity based on alternative definitions (r ranged from 0.89 to 0.97). Daytime and nighttime heat intensity were weakly to moderately correlated with PM_2.5_, O_3_, temperature, and RH (Supplementary Figure S2). Annual heat intensity was highest in the Northwest and West, and lowest in the Southeast and Ohio Valley (Figure 1a and 1b). Heat intensity showed an increasing trend from 2017 to 2022, with peaks in 2018, 2020, and 2022 (Figure 1c and 1d).

**Figure 1.**
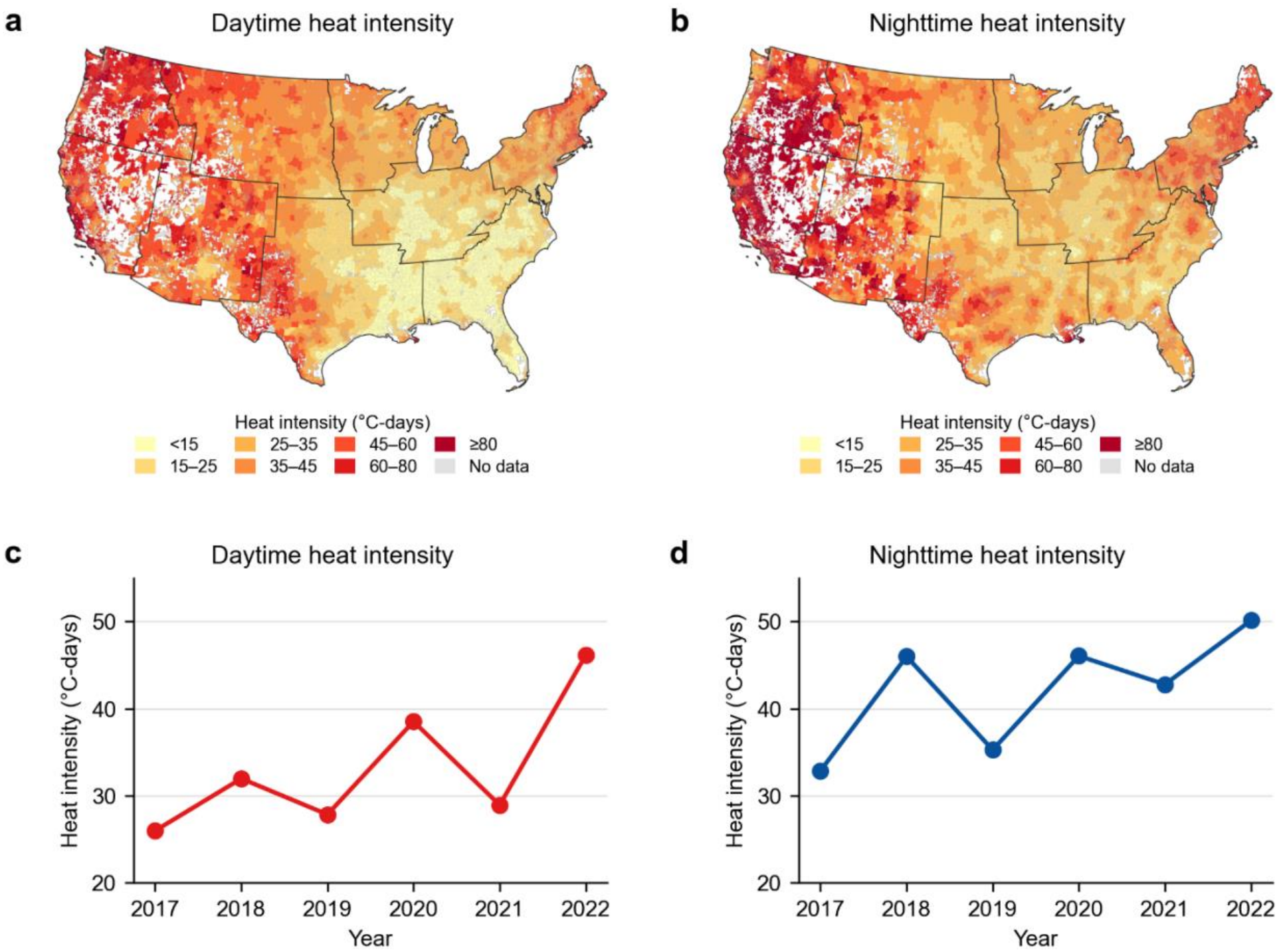
Spatial distribution and temporal trends of long-term daytime and nighttime heat intensity across the contiguous U.S., 2017-2022. (a, b) Mean annual daytime (a) and nighttime (b) heat intensity at the ZIP Code Tabulation Area (ZCTA) level, averaged across 2017-2022; heat intensity categories include the lower bound. (c, d) Annual mean daytime (c) and nighttime (d) heat intensity across ZCTAs, weighted by person-years, for each year from 2017 to 2022. Black lines indicate climate region boundaries.

### Cumulative daytime and nighttime heat intensity and hypertension hospitalization

In models including both exposures, an increase in cumulative daytime heat intensity from the 25th (16.8 °C-days) to the 75th percentile (43.2 °C-days) was associated with a RR of 1.037 (95% CI: 1.030-1.044) for hypertension hospitalization. The RR for nighttime heat intensity (27.7 °C-days to 49.4 °C-days) was 1.003 (95% CI: 0.999-1.008; Figure 2 and Table 2). Reducing daytime heat intensity above the 25th percentile to the 25th percentile would avoid 1.83% (95% empirical CI [eCI]: 1.47%-2.17%) of hypertension hospitalizations, corresponding to 8,200 (95% eCI: 6,608-9,710) hospitalizations per year, or 1.66 (95% eCI: 1.34-1.97) per 10,000 person-years. The attributable burden for nighttime heat intensity was not statistically significant (0.21%; 95% eCI: -0.09-0.49; Table 2).

**Figure 2.**
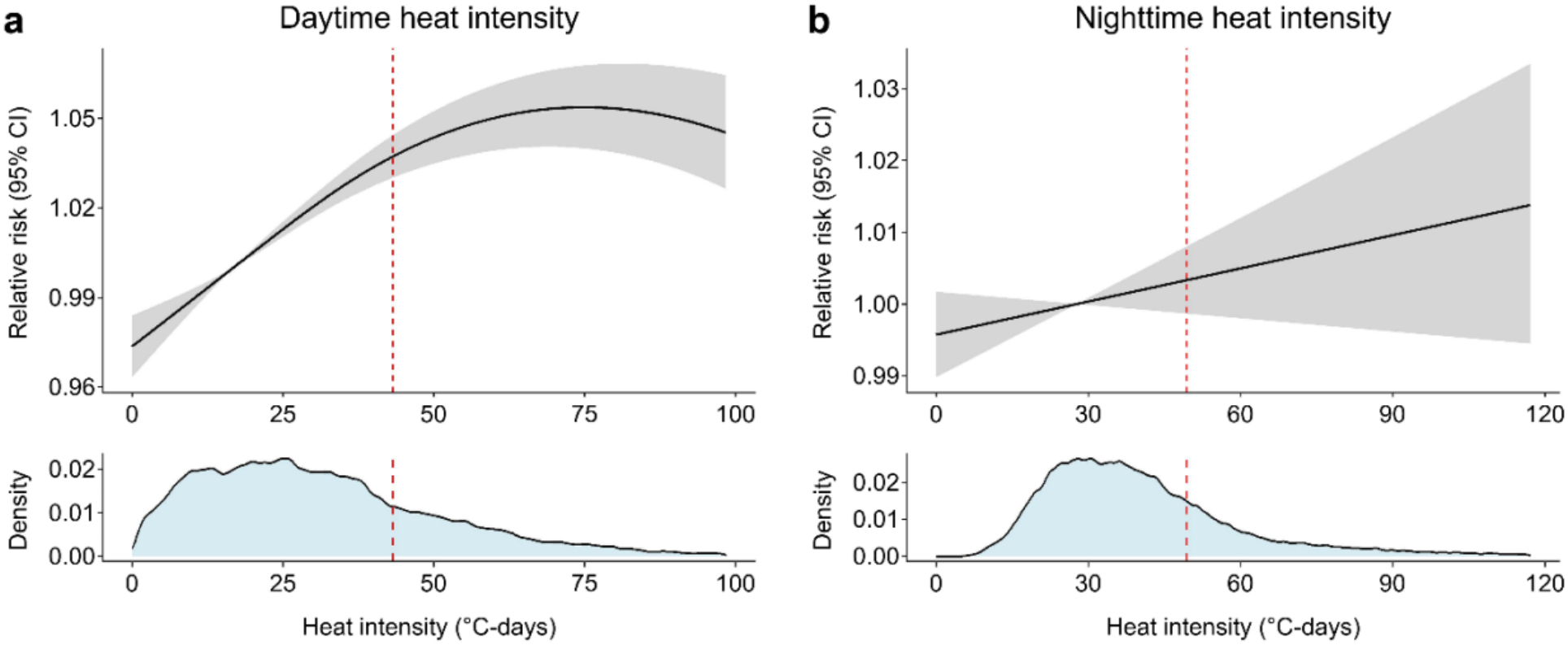
Exposure-response relationships of long-term daytime (a) and nighttime (b) heat intensity with hypertension hospitalizations. Relative risks are referenced to the person-year-weighted 25th percentile of each exposure distribution. Solid black lines represent relative risks; grey shaded areas indicate 95% confidence intervals; red dashed lines represent the 75th percentiles. Lower panels show the exposure distributions. Curves are truncated at the 99th percentile for visualization purposes.

**Table 2.**
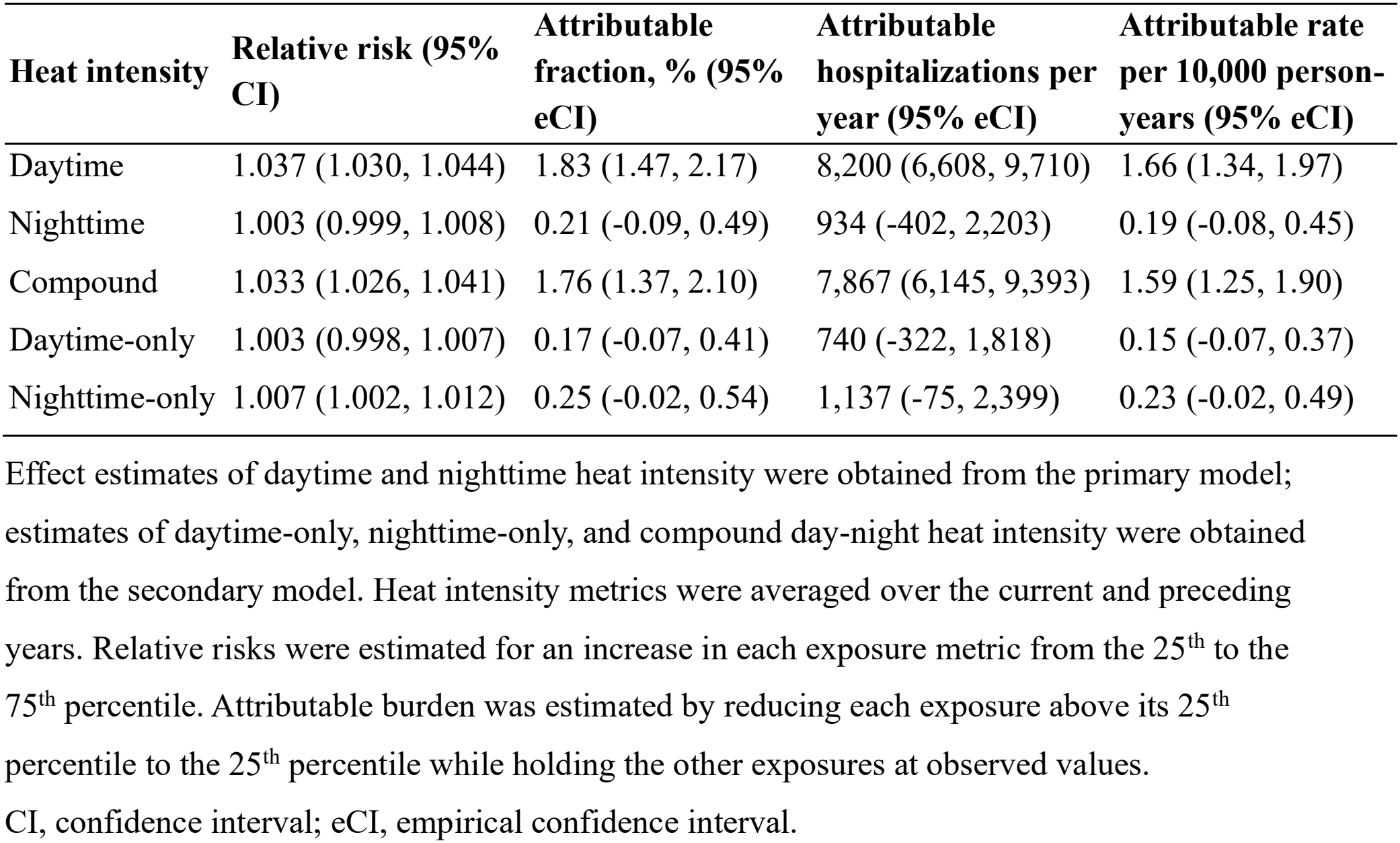
Relative risk and attributable burden of hypertension hospitalization associated with long-term heat intensity.

| **Heat intensity** | **Relative risk (95% CI)** | **Attributable fraction, % (95% eCI)** | **Attributable hospitalizations per year (95% eCI)** | **Attributable rate per 10,000 person-years (95% eCI)** |
|---|---|---|---|---|
| Daytime | 1.037 (1.030, 1.044) | 1.83 (1.47, 2.17) | 8,200 (6,608, 9,710) | 1.66 (1.34, 1.97) |
| Nighttime | 1.003 (0.999, 1.008) | 0.21 (-0.09, 0.49) | 934 (-402, 2,203) | 0.19 (-0.08, 0.45) |
| Compound | 1.033 (1.026, 1.041) | 1.76 (1.37, 2.10) | 7,867 (6,145, 9,393) | 1.59 (1.25, 1.90) |
| Daytime-only | 1.003 (0.998, 1.007) | 0.17 (-0.07, 0.41) | 740 (-322, 1,818) | 0.15 (-0.07, 0.37) |
| Nighttime-only | 1.007 (1.002, 1.012) | 0.25 (-0.02, 0.54) | 1,137 (-75, 2,399) | 0.23 (-0.02, 0.49) |

Effect estimates of daytime and nighttime heat intensity were obtained from the primary model; estimates of daytime-only, nighttime-only, and compound day-night heat intensity were obtained from the secondary model. Heat intensity metrics were averaged over the current and preceding years. Relative risks were estimated for an increase in each exposure metric from the 25<sup>th</sup> to the 75<sup>th</sup> percentile. Attributable burden was estimated by reducing each exposure above its 25<sup>th</sup> percentile to the 25<sup>th</sup> percentile while holding the other exposures at observed values.
CI, confidence interval; eCI, empirical confidence interval.

### Daytime-only, nighttime-only, and compound day-night heat intensity and hypertension hospitalization

In models jointly including daytime-only, nighttime-only, and compound day-night heat intensity, the most pronounced association was observed for compound heat intensity, with a RR of 1.033 (95% CI: 1.026-1.041) for an increase from the 25th to the 75th percentile. Compound heat intensity accounted for 1.76% (95% eCI: 1.37%-2.10%) of hypertension hospitalizations, corresponding to 7,867 (95% eCI: 6,145-9,393) hospitalizations per year (Table 2). Nighttime-only heat intensity was also positively associated with hypertension hospitalization risk (RR: 1.007; 95% CI: 1.002-1.012) for an increase from the 25th to the 75th percentile, but the association declined at higher intensity levels, with no statistically significant attributable burden (Table 2, Supplementary Figure S3). Daytime-only heat intensity did not show a significant association or attributable burden.

### Decomposition of daytime and nighttime heat intensity and hypertension hospitalization

In the exploratory analysis, the associations with hypertension hospitalization differed between daytime-only heat intensity and the daytime component of compound heat intensity. For an increase from 5 to 15 °C-days, the daytime component of compound heat was associated with a higher hospitalization risk (RR: 1.028; 95% CI: 1.021-1.034), whereas the association was non-significant for daytime-only heat (Supplementary Table S2). For an increase from 10 to 20 °C-days, positive associations of similar magnitude were observed for nighttime-only heat (RR: 1.011; 95% CI: 1.006-1.016) and the nighttime component of compound heat (RR: 1.015; 95% CI: 1.011-1.020).

### Effect modification

The association between daytime heat intensity and hypertension hospitalization was stronger among beneficiaries who were non-Hispanic White, not eligible for Medicaid, or residing in urban areas than their counterparts (all FDR-P ≤ 0.02; Figure 3). On the absolute scale, standardized rate differences were significantly larger among beneficiaries aged ≥ 75 years than 65-74 years, non-Hispanic White than non-Hispanic Black or Hispanic beneficiaries, and urban than suburban/rural residents; the difference by Medicaid eligibility did not remain significant (Supplementary Figure S4). For nighttime heat intensity, positive associations were observed among females and urban residents. However, the between-group differences were non-significant after BH-FDR adjustment (Figure 3).

**Figure 3.**
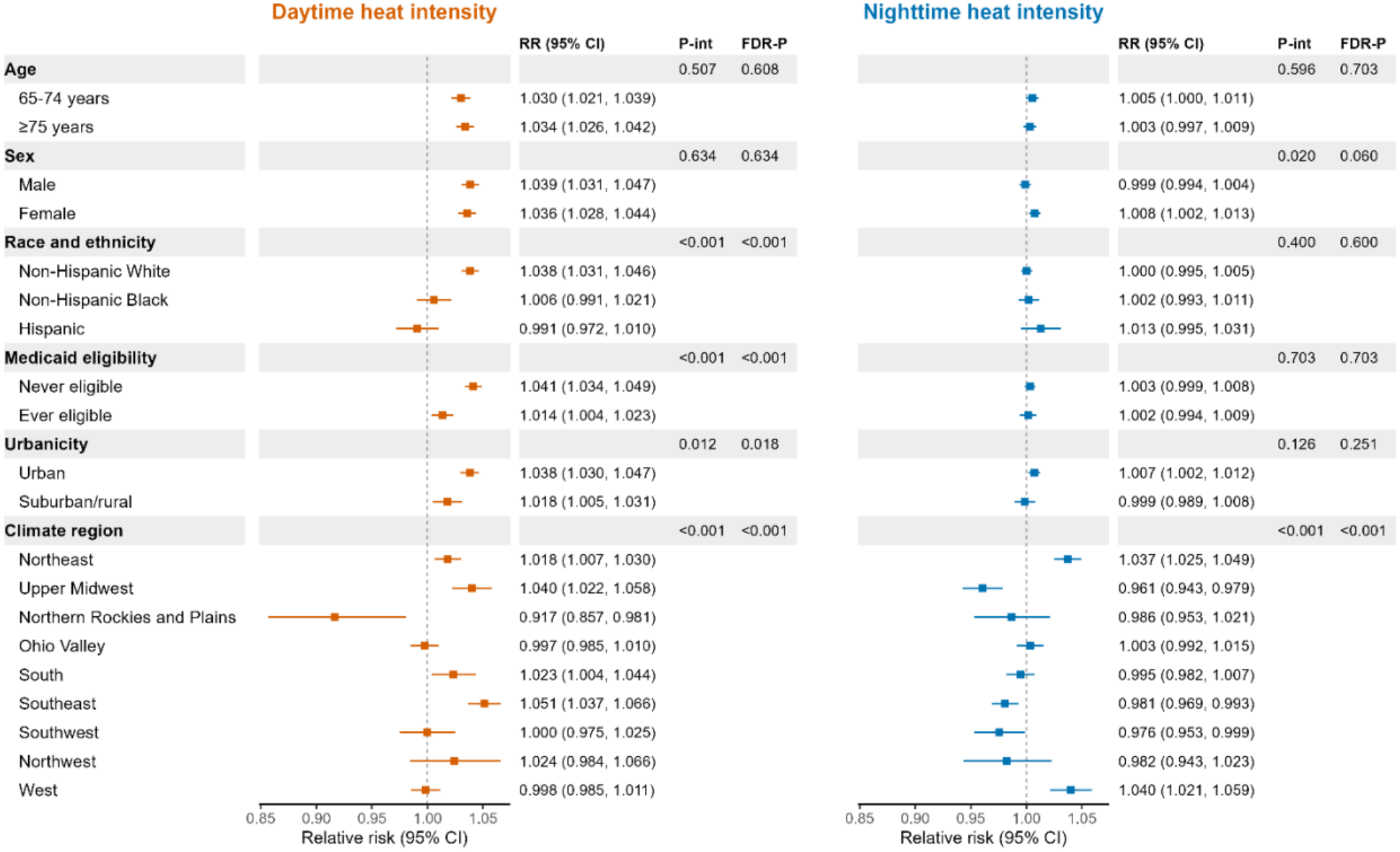
Relative risks (95% confidence interval) of hypertension hospitalization associated with an increase in long-term daytime (left) and nighttime (right) heat intensity from the 25th to the 75th percentile in subgroup analyses. For age, sex, race/ethnicity, Medicaid eligibility, and urbanicity, the 25th and 75th percentiles were calculated from exposure distribution of the entire study population; for climate region, region-specific 25th and 75th percentiles were used due to substantial differences in heat intensity across regions. P-int is the P value for the between-group difference in relative risks. FDR-P is the P value adjusted for multiple testing across the six effect modifiers using the Benjamini-Hochberg false discovery rate method.

The associations also varied across climate regions on both relative and absolute scales. For daytime heat intensity, positive associations were more evident in Southeast, Upper Midwest, South, and Northeast, with the largest RR and absolute rate difference in the Southeast (Figure 3, Supplementary Figure S4). For nighttime heat intensity, positive associations were observed in the West and Northeast, with similar RRs between the two regions and a larger absolute rate difference in the Northeast.

### Sensitivity analyses

The association between daytime heat intensity and hypertension hospitalization remained positive in all sensitivity analyses, including alternative heat definitions, heat exposure metrics, model specifications, and exposure windows. The association was attenuated when using linear terms of exposures or heat day counts, but was stronger when using three-year averages of exposures (lag 0-2 years) or excluding 2020-2022 (Supplementary Figure S5). For nighttime heat intensity, the associations were generally weak and not statistically significant, although significant positive associations were observed in the single-exposure model, when using heat day counts as the exposure metric, or with annual mean temperature adjustment, whereas negative associations were observed when using apparent temperature to define heat or excluding 2020-2022 (Supplementary Figure S5).

## Discussion

In this nationwide cohort of 63.2 million Medicare beneficiaries aged 65 years or older, higher cumulative daytime heat intensity was associated with an increased risk of hypertension hospitalization, whereas a non-significant positive trend was observed for nighttime heat intensity after adjustment for daytime heat. When heat exposure was further decomposed into daytime-only, nighttime-only, and compound day-night heat, compound heat intensity showed the strongest association with hospitalization risk and the largest attributable burden. Exploratory analyses further demonstrated that the association with daytime heat intensity was stronger when daytime heat co-occurred with nighttime heat than when it occurred alone, whereas the magnitude of the association with nighttime heat varied little by the co-occurrence of daytime heat. The association with daytime heat intensity was more pronounced among non-Hispanic White, Medicaid-ineligible beneficiaries, and urban residents, while the absolute risk differences were larger among beneficiaries aged 75 years or older, non-Hispanic White, and urban residents. Geographically, the strongest positive associations were observed in the Southeast for daytime heat intensity and in the West for nighttime heat intensity.

Our study found that long-term cumulative daytime heat intensity was associated with an increased risk of first hypertension hospitalization during the follow-up, particularly when daytime heat co-occurred with nighttime heat. Our findings extend prior evidence on long-term heat exposure and CVD outcomes in three important ways. First, we distinguished the effect of extreme heat from that of general seasonal warmth. A previous Medicare cohort study reported a 6.8% higher risk of first CVD hospitalization per 5.2 °C increase in summer average daily maximum temperature.^8^ Our findings extend this evidence by demonstrating that cumulative exposure to temperatures exceeding locally defined historical thresholds was associated with hypertension hospitalization even after adjustment for seasonal mean temperature, suggesting that extreme heat may contribute additional risk beyond that associated with higher seasonal temperatures. Second, we accounted for both the frequency and magnitude of extreme heat exposure. While a prior Medicare study linked a higher annual number of heatwaves to increased cardiovascular mortality,^9^ our heat intensity metric captured both the occurrence of extreme heat and the extent to which temperatures exceeded historical thresholds. Notably, the association with daytime heat was attenuated when we used the number of heat days as exposure (RR: 1.017 vs. 1.037 for cumulative heat intensity) in the sensitivity analysis, indicating heat day counts alone may not adequately characterize the hypertension hospitalization risk associated with cumulative heat exposure. Third, we distinguished the effects of daytime and nighttime heat exposure. Previous Chinese cohort studies have reported associations of greater heatwave intensity and repeated short-duration heat extremes with incident hypertension,^10,23^ but the relative contribution of daytime, nighttime, or the compound day-night heat exposure remains unclear. By separating these exposure patterns, our study showed that the heat-related hypertension hospitalization risk may be influenced by the co-occurrence of daytime and nighttime heat, in addition to heat frequency and magnitude.

Greater cardiovascular risks associated with compound day-night heat compared with daytime- or nighttime-only heat have also been reported in short-term studies. For example, Yu et al. found higher odds of hypertensive heart disease mortality associated with compound heatwaves (odds ratio [OR]: 1.64) than with daytime-only (OR: 1.39) or nighttime-only (OR: 1.09) heatwaves.^13^ One possible explanation for the stronger effect of compound heat is the increased cardiovascular demands for thermoregulation during the day combined with insufficient physiological recovery at night. A randomized crossover trial in older adults showed that changes in blood pressure and kidney stress markers may persist into the morning following daytime heatwave exposure,^24^ and higher bedroom temperatures have been associated with increased heart rate and reduced heart rate variability during nighttime periods of sleep.^12^ Repeated exposure to both daytime and nighttime heat may therefore contribute to sustained cardiovascular stress and increased risk of hypertension hospitalization. Our results for nighttime heat should be interpreted cautiously. As older adults spend most of the night indoors, outdoor minimum temperature may not represent actual nighttime heat exposure, particularly considering differences in housing conditions and air conditioning use. Furthermore, our effect estimates for nighttime heat varied in direction across model specifications and exposure definitions, suggesting that the null or inverse associations should not be interpreted as evidence of an absence of adverse effects.

For the same increment in cumulative daytime heat intensity, the association with first hypertension hospitalization was stronger among urban residents, non-Hispanic White, and beneficiaries ineligible for Medicaid. The urban-rural difference may partly be explained by the urban heat island (UHI) effect, whereby heat retained by buildings and paved surfaces limits nighttime cooling, potentially increasing the co-occurrence of daytime and nighttime heat. Consistently, a previous Medicare study reported stronger associations between extreme heat and cardiovascular hospitalization in areas with greater UHI intensity.^25^ A stronger association among non-Hispanic White beneficiaries was also observed in a Medicare study of summer average temperature and first CVD hospitalization, although that study reported a stronger association among Medicaid-eligible beneficiaries.^8^ The differences by race and Medicaid eligibility might be related to selective depletion of high-risk individuals in our first-event analysis. Poorer blood pressure control^26^ and greater comorbidity burden^27^ among the non-Hispanic Black and Medicaid-eligible beneficiaries may lead to earlier first hospitalization and removal from the risk set before subsequent periods of more intense heat exposure. Such depletion could attenuate the associations with heat in these groups. Therefore, the weaker associations observed in the non-Hispanic Black and Medicaid-eligible beneficiaries may reflect differences in hospitalization patterns rather than lower susceptibility to heat. It is of note that although the RR for daytime heat intensity did not differ significantly by age, the absolute risk difference was significantly larger among beneficiaries aged 75 years and older than those aged 65-74 years, reflecting their higher baseline hospitalization rate. Thus, these beneficiaries remain a priority population for heat-related hypertension prevention.

The association between cumulative daytime heat intensity and hypertension hospitalization also varied across climate regions, with stronger associations in the Southeast, South, Upper Midwest, and Northeast. In the Southeast and South, high humidity can increase heat strain at a given temperature by limiting heat loss via sweat evaporation.^28^ Older adults may be particularly susceptible as their thermoregulatory capacity declines with age, and their core temperature can begin to rise under less severe combinations of heat and humidity than in younger adults.^29^ The Upper Midwest and Northeast have relatively mild summers, consistent with a study of 50 U.S. cities reporting higher heat-related mortality risk in cities with milder summers, potentially reflecting lower adaptation to extreme heat in cooler climates.^30^ One form of such adaptation is residential AC. In the Upper Midwest and Northeast, the relatively low residential AC access may increase residents’ exposure to daytime heat indoors.^31^ Residential cooling also depends on the type of AC used. In the Northeast, about half of households primarily used individual units,^32^ which may provide less effective cooling than central AC.^33^ Limited residential AC access may also help explain the positive associations with nighttime heat in the Northeast and West. For example, only 49% of households in the marine climate region along the Pacific Coast used AC in 2020.^34^ When outdoor temperatures remain high overnight, homes with limited cooling can retain heat accumulated during the day, prolonging indoor heat exposures.

Our findings suggest that communities with similar warm season mean temperatures may differ in hypertension hospitalization risk depending on the frequency and intensity of daytime heat and its co-occurrence with nighttime heat. The contrast between the 25th and 75th percentiles of cumulative daytime heat intensity was equivalent to about 13 additional days per year with maximum temperatures 2 °C above the local threshold and was associated with a 3.7% higher risk of hypertension hospitalization. At the population level, we estimated approximately 8,200 fewer first hypertension hospitalizations among older adults per year under a hypothetical scenario in which cumulative daytime heat intensity above the 25th percentile was reduced to that level. This estimate highlights the potential population-level burden associated with cumulative heat exposure. Although the U.S. National Weather Service/CDC HeatRisk tool already incorporates overnight temperatures,^35^ local heat warning systems continue to rely predominantly on daytime temperature thresholds. Our findings support incorporating compound daytime and nighttime heat exposure into heat-risk communication and prevention planning. Moreover, beyond informing responses to individual heat events, cumulative heat intensity may provide information for hypertension-related healthcare needs over the warm season. Incorporating these exposure metrics into seasonal hospitalization burden assessments could help guide seasonal healthcare preparedness and resource allocation for older populations in heat-exposed communities.

This study has several limitations. First, we assigned population-weighted ambient temperature estimates at 1 km resolution to residential ZIP codes, which may not reflect individual heat exposure due to differences in indoor conditions, time spent away from home, and AC use. This misclassification may be more pronounced for nighttime heat, as nighttime exposure occurs primarily indoors and is strongly influenced by housing conditions and AC use. Such exposure misclassification could attenuate the observed association, potentially contributing to the null findings for nighttime heat. Second, the primary two-year average heat exposure metric included the calendar year of hospitalization, potentially incorporating heat exposure occurring after hospitalizations. However, the associations remained similar when exposures were averaged over the preceding two years (lag 1-2 years), suggesting that this temporal misalignment had limited influence on our findings. Third, there could be residual confounding by individual socioeconomic status, health behaviors, and healthcare access despite adjustment for Medicaid eligibility and ZIP code-level covariates. In addition, ZIP code-level AC prevalence may not adequately reflect actual household AC use. Fourth, our outcome was restricted to the first hypertension hospitalization during the follow-up, excluding recurrent hospitalizations. Therefore, the estimated attributable burden reflected the potential reduction in first hospitalizations avoided or delayed beyond the study period under the hypothetical heat reduction scenario, rather than the reduction in total hypertension hospitalization burden. Finally, our study was restricted to Medicare beneficiaries aged 65 years or older, limiting generalizability to younger populations and other healthcare or climatic settings.

## Conclusions

In this nationwide cohort of older U.S. adults, higher cumulative daytime heat intensity was associated with an increased risk of first hypertension hospitalization during the follow-up, particularly when daytime heat co-occurred with nighttime heat. Among daytime-only, nighttime-only, or compound day-night heat, compound heat intensity showed the strongest positive association with hospitalization risk and the largest attributable burden. Our findings highlight the importance of accounting for the cumulative heat intensity across the warm season and the co-occurrence of daytime and nighttime heat when assessing heat-related cardiovascular risk. Incorporating these exposure characteristics into heat-risk assessment and public health planning could help inform seasonal healthcare preparedness and targeted heat prevention measures for older adults.

## Data Availability

Medicare data are available upon request to the Centers for Medicare and Medicaid Services. Daily maximum and minimum air temperatures and daily mean vapor pressure are publicly available from Daymet Version 4 R1 (https://doi.org/10.3334/ORNLDAAC/2129). Daily mean PM2.5 concentrations are publicly available from the USHighAirPollutants dataset (https://zenodo.org/records/7884640). Daily maximum 8-hour average ozone concentrations are publicly available from Yale Dataverse (https://doi.org/10.60600/YU/M1WT9R). Normalized Difference Vegetation Index data are publicly available from the PKU GIMMS NDVI dataset (https://doi.org/10.5281/zenodo.8253971). ZIP-level social determinants of health data are publicly available from the US Census Bureau's American Community Survey (https://www.census.gov/data/developers/data-sets/acs-5year.html). PLACES data are publicly available from the Centers for Disease Control and Prevention's PLACES program (https://www.cdc.gov/places/tools/data-portal.html). Rural-Urban Commuting Area Codes are publicly available from the US Department of Agriculture (https://www.ers.usda.gov/data-products/rural-urban-commuting-area-codes). Climate region classifications are available from the National Oceanic and Atmospheric Administration (https://www.ncei.noaa.gov/access/monitoring/reference-maps/us-climate-regions).

https://zenodo.org/records/7884640

https://doi.org/10.60600/YU/M1WT9R

https://www.census.gov/data/developers/data-sets/acs-5year.html

https://www.cdc.gov/places/tools/data-portal.html

https://www.ers.usda.gov/data-products/rural-urban-commuting-area-codes

https://www.ncei.noaa.gov/access/monitoring/reference-maps/us-climate-regions

## Funding

This study was supported by the National Heart, Lung, and Blood Institute of the National Institutes of Health under Award Number R01HL169171. The content is solely the responsibility of the authors and does not necessarily represent the official views of the National Institutes of Health.

## Disclosure of interest

Dr. Chen has received grant funding from the Health Effects Institute and the National Heart, Lung, and Blood Institute. Dr. Lu reported receiving grants from the Sentara Research Foundation; the National Heart, Lung, and Blood Institute, National Institutes of Health; and the Patient-Centered Outcomes Research Institute outside of the submitted work. Dr. Krumholz, in the past three years, has received options for Element Science, OpenEvidence, and Identifeye and payments from F-Prime for an advisory role. He was a co-founder of and held equity in Hugo Health. He is a co-founder of and holds equity in Refactor Health and ENSIGHT-AI. He is a co-founder of medRxiv, and is on the Board of openRxiv (non-paid, volunteer). He is associated with research contracts through Yale University from Janssen, Kenvue, Novartis, and Pfizer. No other disclosures were reported.

## Data availability

Medicare data are available upon request to the Centers for Medicare and Medicaid Services. Daily maximum and minimum air temperatures and daily mean vapor pressure are publicly available from Daymet Version 4 R1 (https://doi.org/10.3334/ORNLDAAC/2129). Daily mean PM_2.5_ concentrations are publicly available from the USHighAirPollutants dataset (https://zenodo.org/records/7884640). Daily maximum 8-hour average ozone concentrations are publicly available from Yale Dataverse (https://doi.org/10.60600/YU/M1WT9R). Normalized Difference Vegetation Index data are publicly available from the PKU GIMMS NDVI dataset (https://doi.org/10.5281/zenodo.8253971). ZIP-level social determinants of health data are publicly available from the US Census Bureau’s American Community Survey (https://www.census.gov/data/developers/data-sets/acs-5year.html). PLACES data are publicly available from the Centers for Disease Control and Prevention’s PLACES program (https://www.cdc.gov/places/tools/data-portal.html). Rural-Urban Commuting Area Codes are publicly available from the US Department of Agriculture (https://www.ers.usda.gov/data-products/rural-urban-commuting-area-codes). Climate region classifications are available from the National Oceanic and Atmospheric Administration (https://www.ncei.noaa.gov/access/monitoring/reference-maps/us-climate-regions).

