## Supplemental material for "Long-term Cumulative Daytime and Nighttime Heat Exposure and Hypertension Hospitalization Among U.S. Medicare Beneficiaries"

### Contents


Text S1. Alternative heat exposure metrics ... 3

Table S1. Distribution of long-term heat exposure metrics and environmental covariates. ... 4

Table S2. Relative risks (95% CIs) of first hypertension hospitalization associated with daytime-only heat intensity, nighttime-only heat intensity, and the daytime and nighttime components of compound heat intensity. ... 5

Figure S1. Flowchart of the exclusion process. ... 6

Figure S2. Spearman correlation coefficients between heat exposure metrics and environmental covariates. ... 7

Figure S3. Exposure-response relationships of long-term daytime only (a), nighttime only (b), and compound day-night (c) heat intensity and hypertension hospitalizations. ... 8

Figure S4. Absolute rate differences per 10,000 person-years (95% confidence interval) of hypertension hospitalization associated with an increase in long-term daytime (left) and nighttime (right) heat intensity from the 25th to the 75th percentile in subgroup analyses. ... 9

Figure S5. Relative risks (95% confidence interval) of hypertension hospitalization associated with an increase in long-term daytime (left) and nighttime (right) heat exposure in sensitivity analyses. ... 10

#### Text S1. Alternative heat exposure metrics

For sensitivity analysis, we constructed four alternative heat exposure metrics to assess the robustness of our findings.

First, we redefined daytime and nighttime heat intensity using the 95th percentile of daily Tmax and Tmin distributions, respectively, during the warm season (May-October) of the 1981-2010 reference period, instead of the 90th percentile used in the primary analysis.

Second, to account for the combined effects of temperature and humidity, we calculated heat intensity based on daily maximum and minimum apparent temperature (AT). AT was derived from daily temperature and water vapor pressure.[1] Following the U.S. Environmental Protection Agency (EPA) climate change indicator for heatwaves, the thresholds for AT were set as the 85th percentile of the daily maximum and minimum AT distributions during July-August of 1981-2010.[2] Annual cumulative AT-based heat intensity was calculated using the same approach as for temperature-based heat intensity.

Third, we calculated annual daytime and nighttime heatwave intensity as the sum of daily Tmax and Tmin exceedances above their respective thresholds during heatwaves, defined as periods of at least two consecutive days with Tmax or Tmin above their corresponding threshold.

Fourth, we calculated the annual numbers of daytime and nighttime heat days separately, defined as the counts of days with Tmax and Tmin exceeding their respective thresholds.

**Table S1. Distribution of long-term heat exposure metrics and environmental covariates.**

| Exposure | Mean | SD | Min. | P25 | Median | P75 | Max. |
|---|---|---|---|---|---|---|---|
| Daytime heat intensity (°C-days) | 32.3 | 21.4 | 0 | 16.8 | 28.4 | 43.2 | 328.8 |
| Nighttime heat intensity (°C-days) | 41.6 | 21.1 | 0 | 27.7 | 37.4 | 49.4 | 318.6 |
| Daytime-only heat intensity (°C-days) | 8.6 | 7.0 | 0 | 3.9 | 7.2 | 11.5 | 97.3 |
| Nighttime-only heat intensity (°C-days) | 17.6 | 9.1 | 0 | 11.3 | 16.1 | 21.9 | 150.7 |
| Compound day-night heat intensity (°C-days) | 47.7 | 34.4 | 0 | 22.8 | 40.7 | 63.0 | 414.4 |
| Daytime component of compound heat intensity (°C-days) | 23.7 | 18.0 | 0 | 10.5 | 19.9 | 32.3 | 255.8 |
| Nighttime component of compound heat intensity (°C-days) | 24.0 | 17.6 | 0 | 11.9 | 20.5 | 30.7 | 240.5 |
| Daytime heatwave intensity (°C-days) | 31.0 | 20.9 | 0 | 15.9 | 27.0 | 41.5 | 325.5 |
| Nighttime heatwave intensity (°C-days) | 40.5 | 21.1 | 0 | 26.6 | 36.1 | 48.1 | 316.9 |
| Daytime heat days (days) | 22.4 | 8.4 | 0 | 17.0 | 22.0 | 27.5 | 89.5 |
| Nighttime heat days (days) | 33.8 | 11.2 | 0 | 25.5 | 32.0 | 40.0 | 112.5 |
| Daytime heat intensity, P95 threshold (°C-days) | 12.6 | 11.5 | 0 | 4.6 | 9.4 | 17.5 | 221.7 |
| Nighttime heat intensity, P95 threshold (°C-days) | 19.3 | 13.2 | 0 | 10.7 | 16.2 | 23.4 | 202.2 |
| Daytime AT heat intensity (°C-days) | 25.4 | 22.5 | 0 | 11.9 | 20.3 | 31.2 | 433.8 |
| Nighttime AT heat intensity (°C-days) | 31.1 | 18.4 | 0 | 18.4 | 27.2 | 38.2 | 328.1 |
| $PM_{2.5}$ ($\mu g/m^3$) | 8.3 | 1.7 | 2.2 | 7.3 | 8.1 | 8.9 | 41.0 |
| $O_3$ (ppb) | 38.1 | 3.9 | 26.3 | 36.3 | 37.5 | 38.8 | 57.5 |
| Warm-season mean temperature (°C) | 21.5 | 3.6 | 8.3 | 18.8 | 21.0 | 23.9 | 32.7 |
| Cold-season mean temperature (°C) | 8.1 | 6.3 | -9.7 | 3.2 | 6.7 | 12.7 | 24.3 |
| Annual mean temperature (°C) | 14.9 | 4.8 | 1.6 | 11.1 | 13.8 | 18.5 | 26.8 |
| Annual mean relative humidity (%) | 59.9 | 10.6 | 21.3 | 60.2 | 63.7 | 65.9 | 83.9 |

All exposures were calculated as the mean of annual values over the current and preceding year (2-year moving average) for each study year (2017-2022). P95 threshold refers to the 95th percentile temperature threshold used to calculate the corresponding heat intensity metrics.

SD, standard deviation; Min., minimum; Max., maximum; P25 and P75, 25th and 75th percentiles of the observed distributions, respectively. AT, apparent temperature; $PM_{2.5}$, fine particulate matter with an aerodynamic diameter $\leq 2.5$ μm; $O_3$, ozone.

**Table S2. Relative risks (95% CIs) of first hypertension hospitalization associated with daytime-only heat intensity, nighttime-only heat intensity, and the daytime and nighttime components of compound heat intensity.**

| Heat exposure | Relative risk (95% CI) |
| --- | --- |
| Daytime-only heat intensity | 0.994 (0.988, 1.001) |
| Daytime component of compound heat intensity | 1.028 (1.021, 1.034) |
| Nighttime-only heat intensity | 1.011 (1.006, 1.016) |
| Nighttime component of compound heat intensity | 1.015 (1.011, 1.020) |

The daytime model jointly included daytime-only heat intensity and the daytime component of compound heat intensity, adjusted for nighttime-only heat intensity; the nighttime model jointly included nighttime-only heat intensity and the nighttime component of compound heat intensity, adjusted for daytime-only heat intensity. Both models used the same spline specification and covariate adjustment as the primary model. Relative risks were estimated for an increase from 5 to 15 °C-days for daytime heat intensity and from 10 to 20 °C-days for nighttime heat intensity, while holding the other heat exposures in each model at observed values.

CI, confidence interval.

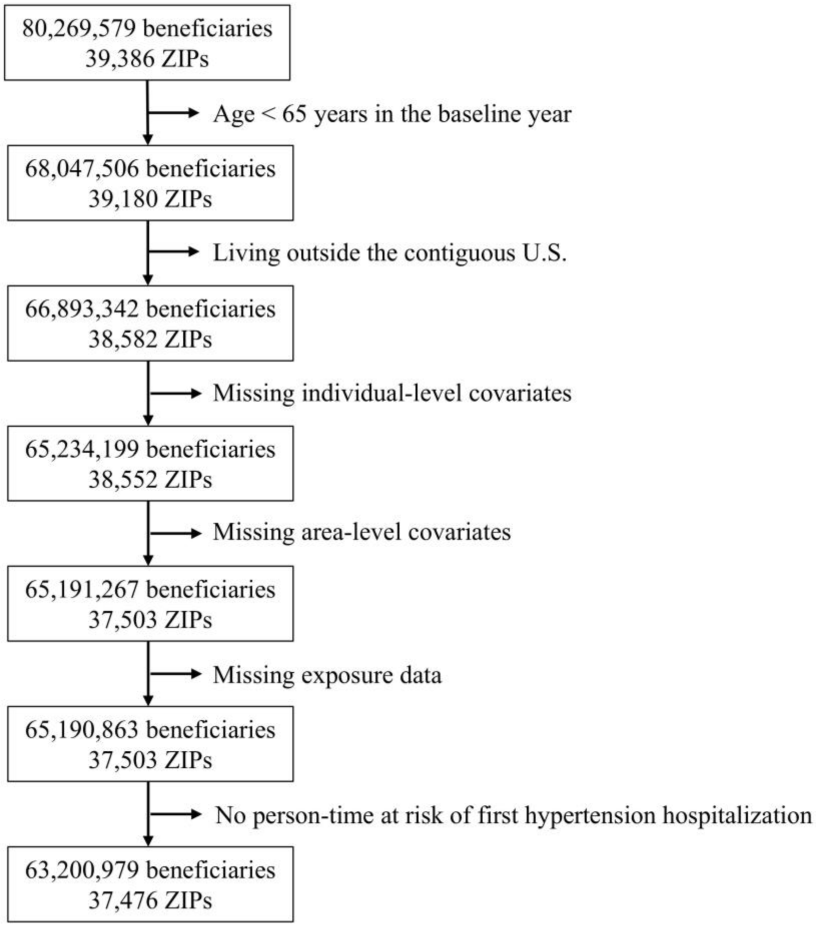


**Figure S1. Flowchart of the exclusion process.**

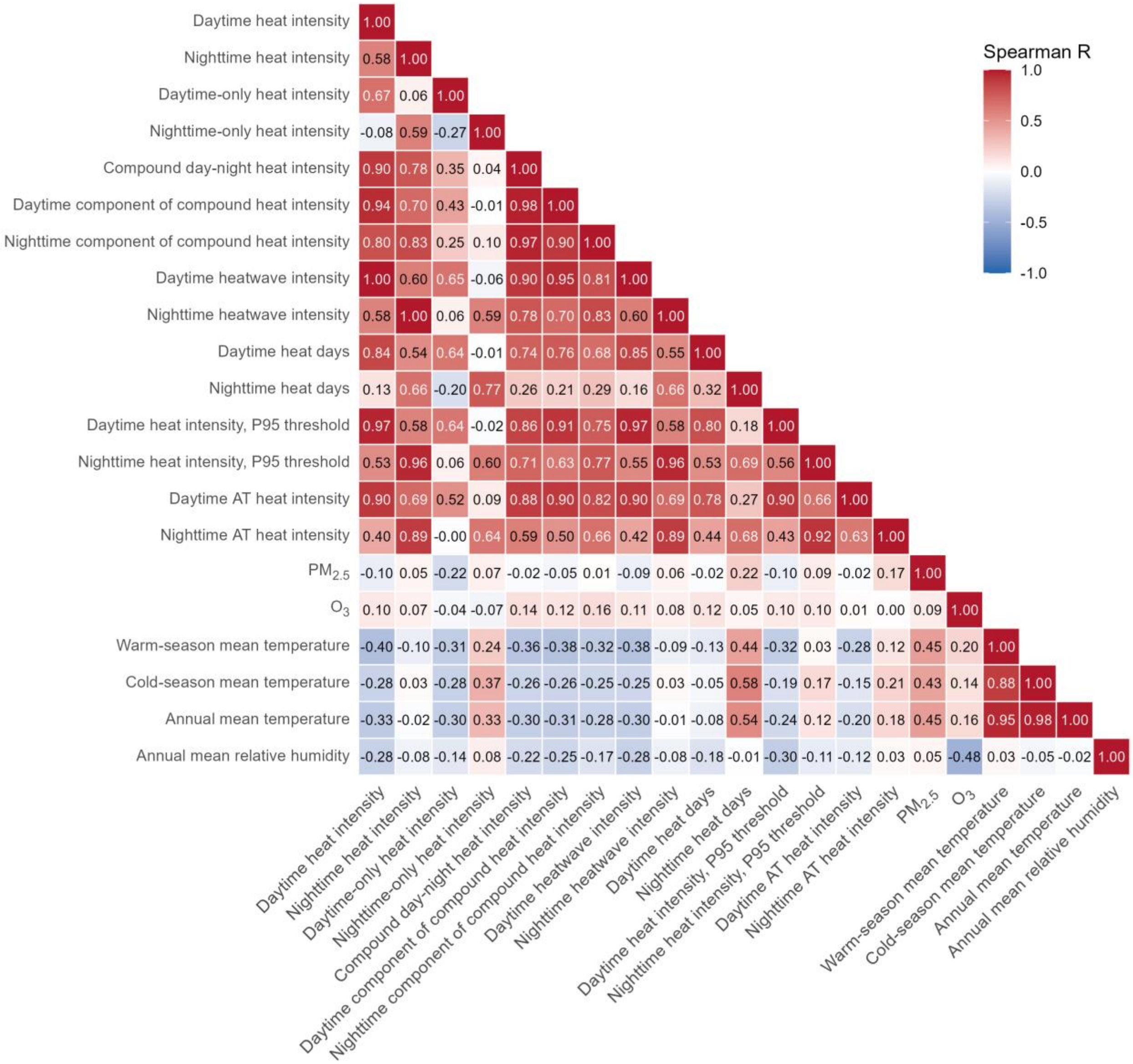


**Figure S2. Spearman correlation coefficients between heat exposure metrics and environmental covariates.**

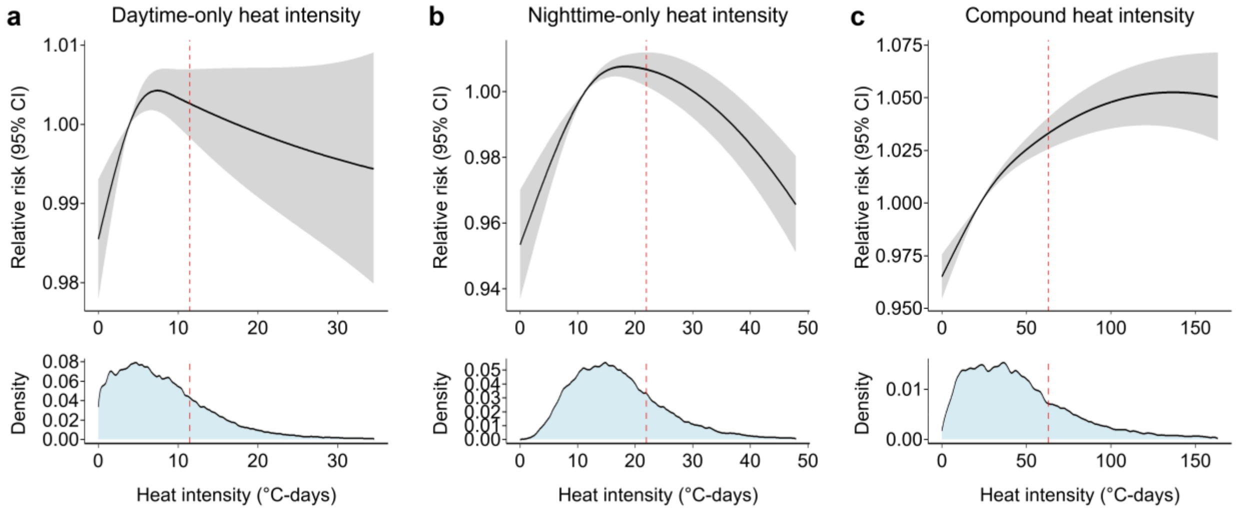


**Figure S3. Exposure-response relationships of long-term daytime only (a), nighttime only (b), and compound day-night (c) heat intensity and hypertension hospitalizations.** Relative risks are referenced to the person-year-weighted 25th percentile of each exposure distribution. Solid black lines represent relative risks; grey shaded areas indicate 95% confidence intervals; red dashed lines represent the 75th percentiles. Lower panels show the exposure distributions. Curves are truncated at the 99th percentile for visualization purposes.

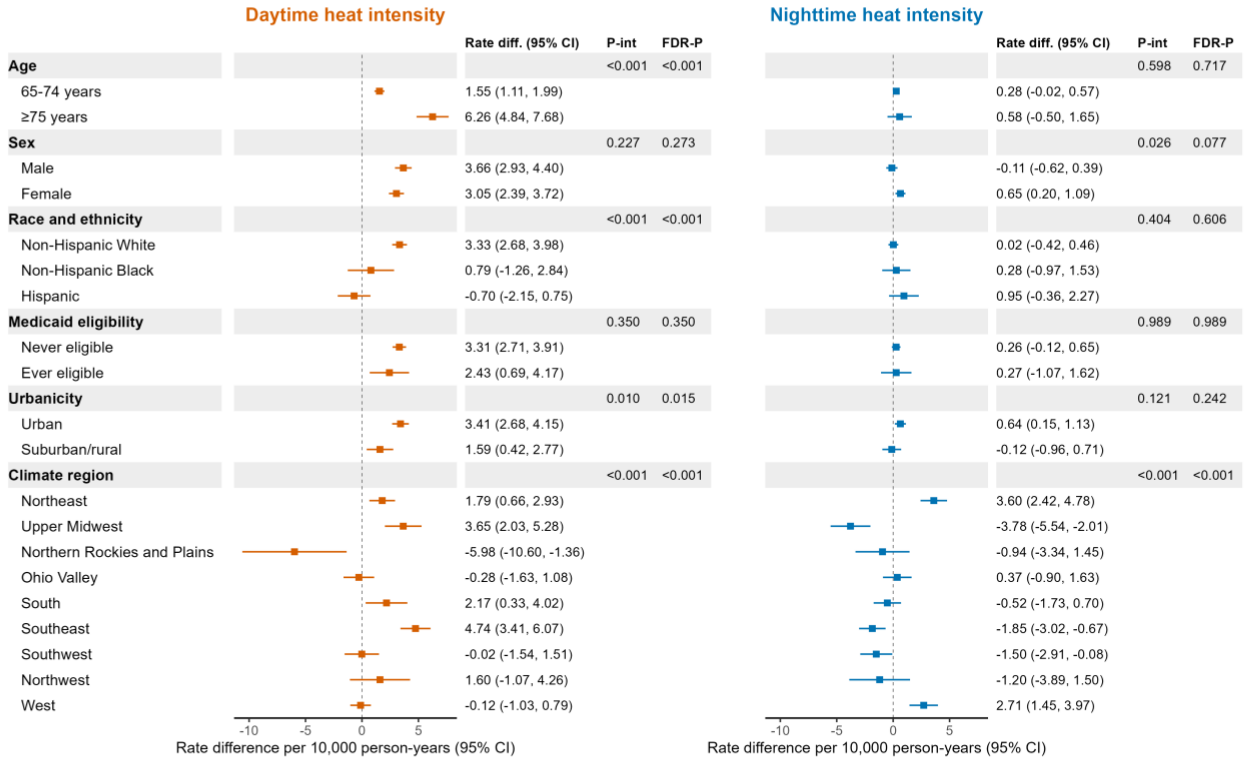


**Figure S4. Absolute rate differences per 10,000 person-years (95% confidence interval) of hypertension hospitalization associated with an increase in long-term daytime (left) and nighttime (right) heat intensity from the 25th to the 75th percentile in subgroup analyses.** For age, sex, race/ethnicity, Medicaid eligibility, and urbanicity, the 25th and 75th percentiles were calculated from exposure distribution of the entire study population; for climate region, region-specific 25th and 75th percentiles were used due to substantial differences in heat intensity across regions. P-int is the P value for the between-group difference in absolute risk differences per 10,000 person-years. FDR-P is the P value adjusted for multiple testing across the six effect modifiers using the Benjamini-Hochberg false discovery rate method. CI, confidence interval.

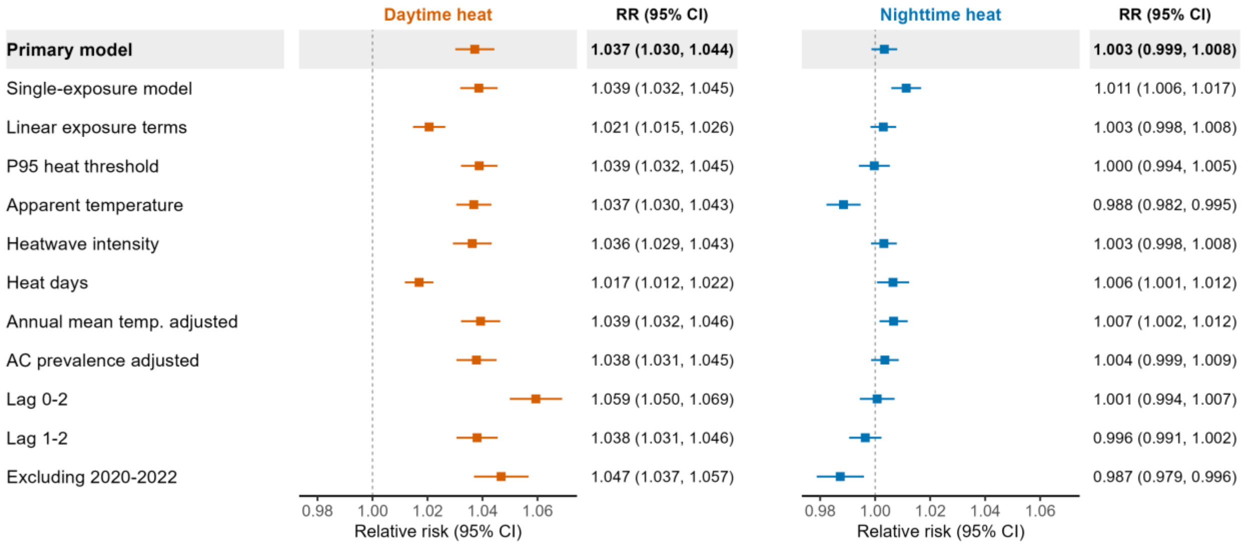


**Figure S5. Relative risks (95% confidence interval) of hypertension hospitalization associated with an increase in long-term daytime (left) and nighttime (right) heat exposure in sensitivity analyses.** Sensitivity analyses included (1) Single-exposure model: daytime and nighttime heat intensity were analyzed separately without mutual adjustment; (2) Linear exposure terms: heat intensity metrics were included as linear terms instead of splines; (3) P95 heat threshold: heat intensity was defined using the 95th percentile as the threshold instead of 90th percentile; (4) Apparent temperature: heat intensity was defined using the apparent temperature (85th percentile as the threshold); (5) Heatwave intensity: heat intensity during heatwaves, defined as periods of at least two consecutive days with Tmax or Tmin above their corresponding threshold; (6) Heat days: annual numbers of heat days; (7) Annual mean temp. adjusted: adjustment for annual mean temperature instead of warm- and cold-season mean temperatures; (8) AC prevalence adjusted: models were additionally adjusted for AC prevalence; (9) Lag 0-2: exposures were averaged over the current and previous two years; (10) Lag 1-2: exposures were averaged over the previous two years; and (11) Excluding 2020-2022: analyses excluded data from 2020-2022. For analyses using the 95th percentile threshold, apparent temperature, heatwave intensity, and heat day counts, relative risks were calculated for an increase from the 25th to the 75th percentile of each metric's own exposure distributions. All other analyses used the 25th and 75th percentiles of the primary exposure distribution.
